# Barriers and facilitators to seeking emergency medical care for young adults with acute stroke – a qualitative study

**DOI:** 10.64898/2026.12.24.26371438

**Authors:** Dylan G. Jones, Haley Huggins, Paul K.J. Han, Lester Y. Leung

## Abstract

**Background:** Youngs adults with acute stroke often present to emergency medical care later than older adults, but reasons for this delay have not been identified.

**Methods:** Patients seen at the Stroke Clinic were invited to participate in qualitative semi-structured interviews about their initial experience seeking and receiving medical care for first time acute stroke. Purposeful sampling was implemented to increase diversity in sex, race, and stroke etiology. Interviews were audio-recorded and transcribed. A constant comparative method was used to develop a coding schema, find consensus, and iteratively explore emergent themes until thematic saturation was achieved.

**Results:** Thirteen patients agreed to participate in the study: 8 were women, and 4 were non-white. The participants described several common barriers and facilitators to seeking emergency medical care at stroke onset: these clustered around knowledge gaps or assets, physical circumstances, and financial circumstances. Knowledge gaps included limited recognition of stroke symptoms, unawareness of stroke as a condition affecting young adults, and alternative explanations for symptoms as barriers to seeking care, whereas knowledge assets included prior knowledge of stroke symptoms (e.g. from family). Some patients sought medical care only after identifying what they perceived to be concerning characteristics of symptoms (e.g. persistent, associated with pain), reflecting educational challenges in establishing optimal thresholds for seeking care. Physical circumstances included circumstances at the onset of stroke (e.g. being alone, being unable to call for help) as a barrier or presence of a companion as a facilitator. Financial circumstances such as prioritization of work over health and concerns over insurance coverage were barriers to seeking care.

**Conclusion:** Knowledge of stroke continues to drive patient decisions to seek emergency medical care, but physical circumstances and financial concerns also affect this decision and may be useful targets for interventions to improve patient healthcare-seeking strategies.

## 1. Background

Young adults with acute stroke present to emergency medical care later than older adults with stroke, but the reasons for this delay are not well established. [1–2] Delay in presentation to emergency care may affect eligibility for acute stroke treatments (e.g. intravenous thrombolysis, thrombectomy) and functional outcomes, even for younger adults who tend to present with milder stroke deficits. [3–4] While young adults may be treated with thrombolysis at similar or slightly higher rates than older adults in the U.S., it may be the case that treatments rates for young adults should be much higher (if they presented to care on time) as they are less likely to have comorbidity contraindications to thrombolysis. [5]

In our prior quantitative assessment of factors associated with delay in seeking emergency medical care for young adults, we identified only a few demographic and medical factors associated with delay (single status, unemployed status, and diabetes). [6] In this study, we sought to leverage qualitative methods to interview young stroke survivors directly in order to more effectively identify both barriers and facilitators of seeking emergency medical care at stroke onset.

## 2. Methods

### 2.1. Study design, participants, and data collection

This study employed individual semi-structured qualitative interviews of young adults (age 18-50) with acute stroke to explore barriers and facilitators to seeking emergency medical care at stroke onset. Participants were recruited during face-to-face outpatient encounters in the Stroke Clinic at a tertiary care medical center (Tufts Medical Center, Boston, MA). Participants were adults ages 18-50 at first stroke onset. Purposeful sampling was implemented to increase diversity in sex, race, and stroke etiology. Participant characteristics were collected from the electronic medical record including demographics, medical history, stroke subtype, and stroke etiology. One-on-one interviews were conducted by investigators with prior training and experience with qualitative interviews (DGJ, LYL). Interviews were audio-recorded and transcribed verbatim by DGJ and HH.

### 2.2. Interview content

The interview guide included both open-ended questions and closed-ended probes to explore how they experienced their initial symptoms at stroke onset, their thought processes and decisions, and the factors that influenced those decisions (Additional File 1). The guide was developed by three investigators (DGJ, HH, LYL) and was pilot tested with two patients from which the initial codebook was developed. Single interviews were conducted in phases of 2-3 interviews with iterative revisions to the interview guide to explore unanticipated themes. Interviews were repeated until thematic saturation was achieved.

### 2.3. Data analysis

Two investigators (DGJ, HH) performed line-by-line coding of anonymized interview transcripts (Additional File 2). Three investigators (DGJ, HH, LYL) developed an initial codebook through independent review and team-based reconciliation of the first two coded transcripts, using a “grounded theory” approach to categorize thematic content in a hierarchical logically coherent conceptual schema [7–8]. Through a “constant comparative” method, emergent themes were incorporated into the codebook following each phase of interviews, independent coding, and coding reconciliation [9]. The investigators met at the end of each phase (with inclusion of PKJH starting at the midpoint of the analysis) to discuss coding and recruitment decisions, resolve disagreements, and revise the interview guide and codebook.

## 3. Results

A total of thirteen young stroke survivors agreed to participate in the study and completed interviews. Participant characteristics are shown in Table 1.

**Table 1.** Characteristics of patient participants.

| **Characteristic** | **Subcategory** | **n** |
|---|---|---|
| Sex | Men<br>Women | 5<br>8 |
| Race | Black<br>White<br>Other | 2<br>9<br>2 |

### 3.1. Barriers to seeking emergency care

Young stroke survivors described a variety of barriers to seeking emergency care: knowledge gaps, physical circumstances, and financial circumstances were identified as the most frequent and impactful factors (Table 2).

**Table 2.** Participants’ responses regarding barriers of seeking emergency care.

| **Categories** | **Subcategories** | **Representative quotations** |
|---|---|---|
| Knowledge gaps | Unaware stroke can affect young people | “But I just like tend to ignore things like that because I was young and healthy.” – P3 |
| Knowledge gaps | Narrow understanding of symptoms | “And I wasn't in pain and I didn't have those other stroke symptoms.” – P4 |
| Knowledge gaps | Alternative explanations | “I thought that I was just having Bell's Palsy. So I was like okay this is annoying but it's probably something that will recover.” – P2 |
| Physical circumstances | Solitude | “I couldn't say help, I couldn't say anything. I was just there so I fell, I'm on the floor and I stay there for about an hour.” – P1 |
| Financial circumstances | Prioritization of work | “Probably not because I was debating and fighting with her even up until the very end because I had 8 hours of clients that day” – P9 |
| Financial circumstances | Insurance concerns | “Noo that's outside of insurance!” – P2 |

**P# = Participant number.**

#### 3.1.1. Knowledge gap – Unaware stroke can affect young people

Participants were frequently unaware that stroke could affect young people and described encounters with medical providers who also were unfamiliar with this concept.

> “When I look back at it now…obviously all signs point to having a stroke but, you know, I was only 32. I was completely healthy. Never any health problems, it wasn’t even a thought on my mind.”*.” – Participant 13*

Several participants indicated that their prior perceptions of good health tied to their youth interfered with their recognition of the potential for a serious illness like stroke affecting them.

> “I just like tended to ignore things like that because I was young and healthy.” – *Participant 3*
>
> “I thought I knew exactly…what a stroke looked like and never thought that I would be at risk.” – *Participant 4*

#### 3.1.2. Knowledge gap – Narrow or limited understanding of stroke symptoms

Some participants expressed that they had some prior knowledge of stroke symptoms, but that knowledge was limited and did not reflect their actual experience of stroke symptoms. Prior knowledge was obtained from public health messaging about stroke symptoms and from personal perceptions of how serious medical illnesses manifest. For example, the absence of pain convinced at least one participant to delay seeking medical care.

> *“*I wasn’t in pain and I didn’t have those other stroke symptoms”*.” – Participant 4*

Fluctuating symptoms were not readily recognized as a potential pattern for acute stroke symptoms.

> *“* It was fading in and out that whole time so…I don’t know if it’s a stroke. Maybe it’s something else.” *– Participant 1*

Finally, public health campaigns to teach stroke symptoms such as the FAST acronym provide education on a narrow spectrum of stroke symptoms. However, in reality, there are many other potential stroke symptoms that are not accounted for in this acronym and not broadly taught to the general public. [10] This limited, pragmatic education in at least one case interfered with recognition of a common stroke symptom:

> “I never would have thought that it was a stroke because I could still smile…I knew those, I could smile, I could stick out my tongue, I was verbally responsive, you know, I could use both hands.” – *Participant 4*

#### 3.1.3. Knowledge gap – Alternative explanations for symptoms

When faced with acute stroke symptoms, participants often generated narratives that provided alternative explanations for the symptoms. Most of these alternative explanations were considered benign and not warranting immediate medical attention.

> *“*I thought that I was just having Bell’s Palsy. So I was like okay this is annoying but it’s probably something that will recover.*” – Participant 2*
>
> “I didn’t think it was serious because I had never experienced this… I don’t know, maybe an allergic reaction? But I also remember I didn’t really eat breakfast that day, I only had an apple. I thought it was just something falling asleep or numb.” – *Participant 2*

Several participants attributed common stroke symptoms (aphasia, hemiparesis, hemianopia) to exhaustion or stress.

> *“*I was just working a lot so I just figured that was what it was from.*” – Participant 3*
>
> *“*I just thought that was odd. But there was no pain, I was confused because huh that’s strange that my vision over there was gone but I figured it was just stress.” – *Participant 4*

#### 3.1.4. Physical circumstances – Solitude

In a prior quantitative study, factors associated with delay in presentation to emergency care for young adults with stroke included single status and lack of employment. [6] One potential explanation is that people with these characteristics are more often alone and unaccompanied by partners or coworkers who might otherwise be able to call emergency medical services upon detection of stroke symptoms.

For some participants, developing speech difficulty while unaccompanied was a barrier to seeking emergency medical care, even when they recognized that they needed help. In these circumstances, they observed that they were not able to call for help due to the inability to speak.

> “I woke up to use the bathroom and noticed that my left side wouldn’t work. And so I’m in the bathroom and I’m like oh my god, but I said oh my god in my mind because I couldn’t talk. My speech was gone too. So in the bathroom for like an hour my daughter’s at home but they’re in the room with the AC on. I couldn’t say help, I couldn’t say anything. I was just there so I fell, I’m on the floor and I stay there for about an hour. A full hour.” – *Participant 1*

#### 3.1.5. Financial circumstances

Several participants described prioritizing work responsibilities over their health at the onset of stroke symptoms. One participant who was seeking employment at the time of stroke onset was reluctant to go to the hospital due to an impending job interview.

> *“And I wasn’t working and was having a job interview on Monday, I had to make it, it was Saturday, and I’m like “I have to go to my job interview”.” – Participant 1*

For participants who were at work at stroke onset, the potential repercussions of leaving work also entered into their decision-making regarding seeking medical care:

> *“Probably not because I was debating and fighting with her even up until the very end because I had 8 hours of clients that day” – Participant 9*

In addition to concerns regarding employment, some participants expressed concerns regarding the costs of emergency medical care, specifically whether their insurance would cover the costs of transportation by ambulance.

> *“Noo that’s outside of insurance!” – Participant 2*

In one interview, the wife of the participant (who did not have health insurance at stroke onset) described initially seeking out a site where the participant could be evaluated and she could pay for the care:

> *“What do I have to do if I don’t have insurance, how am I going to pay this, how am I going to do this?” – Participant 8’s wife (proxy account)*

### 3.2. Facilitators to seeking emergency care

In contrast to the aforementioned barriers to seeking emergency care, several participants described how their knowledge of stroke and the presence of another person at stroke onset facilitated the decision to seek care (Table 3).

**Table 3.**
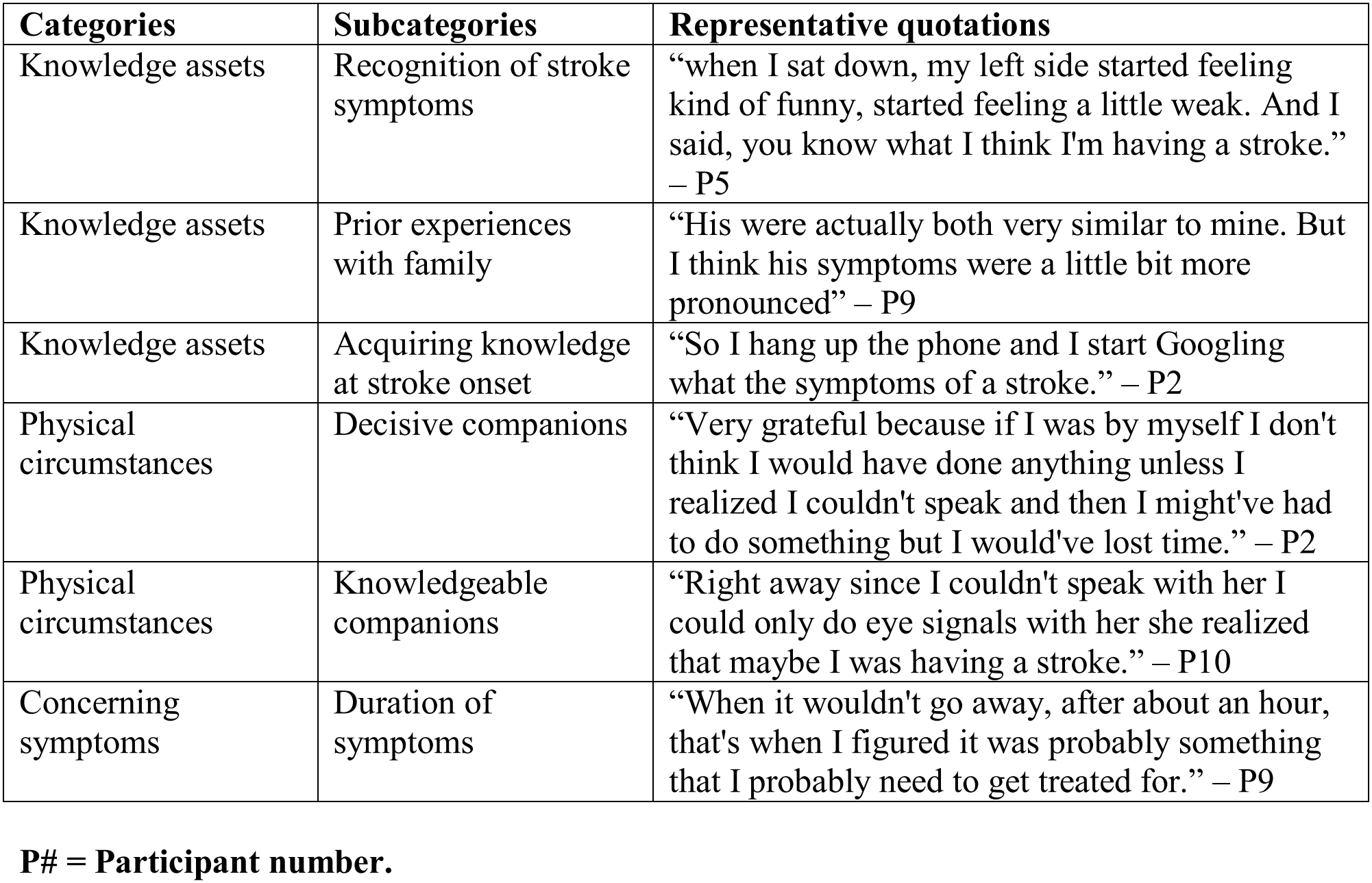
Participants’ responses regarding facilitators of seeking emergency care.

#### 3.2.1. Knowledge assets

Some participants had sufficient knowledge of both the potential for stroke and the clinical manifestations of stroke to entertain this diagnosis at stroke onset. For example, one participant was aware of the risk for stroke associated with her hypertension, whereas another recognized unilateral weakness as a symptom of stroke.

> *“Well, someone in my building had had a stroke previously and plus I know that my blood pressure can cause a stroke if I don’t keep it down and so I knew that a stroke could be something that could happen to me.” – Participant 1*
>
> *“When I sat down, my left side started feeling kind of funny, started feeling a little weak. And I said, you know what I think I’m having a stroke.” – Participant 5*

Some participants indicated that their knowledge of stroke was derived from prior experiences with other people who had strokes (e.g. family members). One participant noted similarities between her own symptoms and those experienced by her uncle:

> *“His were actually both very similar to mine. But I think his symptoms were a little bit more pronounced” – Participant 9*

When prior knowledge of stroke was limited, participants sometimes acquired additional knowledge about stroke in the midst of their symptoms. One participant sought out information about stroke symptoms on the internet en route to the hospital:

> *“So I hang up the phone and I start Googling what the symptoms of a stroke.” – Participant 2*

As noted above, some knowledge of stroke symptoms did not necessarily facilitate recognition of stroke; this depended in part on whether the symptoms experienced by the individual conformed to their prior understanding of how stroke manifests.

> *“And I didn’t understand because I thought stroke was face going limb. Can’t speak. You know, whole half side of your body going limp. You know, that kind of stuff.” – Participant 12*

#### 3.2.2. Physical circumstances – Companions

The presence of companions (e.g. family members, friends, coworkers) facilitated access to medical care in a few ways. In some cases, a companion was able to arrange transportation and identify a site where care could be obtained. The wife of one participant sought out a clinic at which her husband could be evaluated:

> *“So for that reason, I went first to the clinic. I paid cash, I drive him there.” – Participant 8’s wife (proxy account)*

For some participants who were not able to activate emergency medical services themselves due to their stroke deficits, a companion called emergency medical services for them.

> *“I was conscious, but I couldn’t talk or move or anything like that; I was like a vegetable. Then, she called 911.” – Participant 6*

Even for participants who were physically capable of arranging transportation to a hospital, companions frequently played a role in deciding to seek care. Some participants reflected that they would not have sought care (or would have sought care later) had another person not been present at stroke onset:

> *“Very grateful because if I was by myself I don’t think I would have done anything unless I realized I couldn’t speak and then I might’ve had to do something but I would’ve lost time.” – Participant 2*

In addition to being decisive, some companions had knowledge of stroke symptoms that enabled them to recognize what was happening to the participants. For example, one participant with aphasia was able to convey to her daughter that something was wrong despite her inability to speak:

> *“Right away since I couldn’t speak with her I could only do eye signals with her she realized that maybe I was having a stroke.” – Participant 10*

### 3.3. Concerning symptoms - taking action with limited knowledge

Some participants were aware that they were experiencing unusual symptoms but were not aware of what those symptoms signified. Interestingly, this perception of the unusual nature of a symptom did not necessarily convey to the individual a need to seek medical care.

> *“Then I was like, okay this is really weird. But still had zero idea what was happening because, not only had I never had symptoms of this ever, I also just was not familiar with strokes, even what the symptoms would be even in old people.” – Participant 2*

Absent a recognition that their symptoms were due to stroke, several participants identified other characteristics of symptoms that increased their perception of danger (e.g. increasing severity of deficits). For one participant who initially experienced difficulty with vision, the subsequent difficulty with moving a limb was more concerning:

> *“Yeah I really didn’t think it was anything dangerous until I felt that sensation of my right and my left sides of my body weren’t really connected anymore. And when and when I was asked to raise my right and I and my right leg and I struggled and really couldn’t do it that’s when I knew it was serious.” – Participant 4*

For another participant, the duration of the symptoms (as opposed to any new or more severe symptoms) increased her level of concern:

> *“When it wouldn’t go away, after about an hour, that’s when I figured it was probably something that I probably need to get treated for.” – Participant 9*

In contrast to the absence of pain reassuring some participants that their symptoms were benign, at least one participant described the presence of pain as a reason to seek medical care (although he did not consider his symptoms to be suggestive of stroke):

> *“But I was in pain, so my wife said that once I got to work to check into the hospital, because that’s where I worked” – Participant 12*

## 4. Discussion and Conclusion

### 4.1. Discussion

To our knowledge, this is the first study to qualitatively assess barriers and facilitators to seeking emergency care for young adults with acute stroke. This study identified knowledge gaps as well as physical (solitude) and financial barriers to seeking care, and it underscores how the converse (prior knowledge of stroke, the presence of a knowledgeable and decisive companion) can mitigate delay from these factors. Prior cohort studies have generally demonstrated later onset-to-presentation times for younger adults with stroke but have not been able to elucidate the reasons for this delay. [1–2, 6] With the insights gained from young stroke survivors in this study, there may be opportunities to target barriers to seeking emergency care, reduce onset-to-presentation times, and hopefully improve patient eligibility for acute treatments.

Knowledge gaps and assets continue to be a primary driver in patient decision-making to seeking emergency care for stroke. [11–15]

In addition to knowledge gaps, solitude was frequently identified as a barrier. This finding is consistent with associations between delay in presentation to emergency care for acute stroke and both single status and unemployed status identified in our prior retrospective cohort study. [6] Common stroke deficits such as aphasia, hemiparesis, and hemineglect may impair the ability of the patient to activate emergency medical services. Interestingly, while anosagnosia (inability to recognize deficits) is traditionally associated with impairment of the nondominant parietal lobe, some of our participants with strokes affecting other parts of the brain also described impaired perception of danger or health concern despite (at times) correctly recognizing their symptoms as concerning symptoms. While solitude as a social construct may not have direct opportunities for health care delivery interventions, the spread and evolution of wearable technologies and mobile cellular devices may offer additional options for people to activate emergency medical services or receive prompts that may aid recognition of stroke symptoms.

Financial circumstances represent a barrier to seeking care that likely disproportionately affects young adults with stroke. Younger adults are more likely to be employed, less likely to have sufficient health insurance coverage, and may be less likely to have sufficient financial reserves to handle catastrophic health care costs. [16] Additionally, younger adults are more likely to have dependents (children, elderly adults) that might require additional, costly, emergency caregiver services if the young adult with stroke were to be hospitalized for stroke symptoms. There are few interventions or financial resources aimed at supporting young patients with a final confirmed diagnosis of acute stroke, let alone any public health interventions aimed at mitigating the costs of seeking emergency care for stroke symptoms among working age adults. Considering the potential societal economic burden of reduction in workforce resulting from the sizable proportion of young adults with stroke who have to either take an extended leave from work or are unable to reenter the workforce, there may be an opportunity to support health care-seeking behavior in the context of potential stroke symptoms by requiring public and private insurance plans to cover emergency medical services for presenting symptoms highly suggestive of disabling stroke. [17]

This study has several strengths. First, this is the only study to our knowledge engaging young stroke survivors in qualitative interviews to assess factors affecting their health care decision-making in the prehospitalization phase of stroke. Second, our center is a referral center for young stroke survivors drawing from a surrounding downtown urban business district and a community hospital serving predominantly young, immigrant, working class communities. It additionally has a unique, outpatient, longitudinal care program for young adults with stroke. Third, this study follows and builds upon findings from a prior quantitative assessment of factors associated with delay in presentation to emergency medical care for young adults with stroke. [6]

This study also has some limitations. First, professional transcription and coding software were not used due to budgetary considerations, so all transcription, coding, and analysis were all performed by the research team with simple tools. Second, our sample was relatively small, again due to budgetary constraints, but it was considered reasonable to adequately explore the themes relevant in this study [18–19].

### 4.2. Conclusion

For young adults with stroke, limited knowledge of the potential for stroke in young people and of the spectrum of clinical manifestations of stroke may contribute to delay in seeking emergency medical care. While there continue to be opportunities to improve public knowledge of stroke, this study also identifies potential opportunities to improve access to emergency care for young adults with stroke who are unaccompanied at stroke onset or for whom financial circumstances affect the decision to seek care.

List of Abbreviations:

FAST: Face, Arm, Speech, Time.

## Declarations

### Ethics approval and consent to participate

All procedures in this study were approved and in accordance with ethical standards of the Tufts Medical Center Institutional Review Board (#12002) and the 1964 Helsinki declaration and its later amendments. Informed consent was obtained from all individual participants included in the study.

### Consent to publish

All individual participants provided consent to publication of this study’s results as a part of the informed consent process.

### Availability of data and materials

Study materials can be made available upon reasonable request to the corresponding author.

### Competing interests

None.

## Funding

Not applicable (This research did not have any funding sources).

### Authors’ Contributions

DGJ was primarily responsible for the study conception and design, acquisition of data, analysis and interpretation of data, and drafting and revisions of the manuscript. HH was responsible for acquisition of data, analysis and interpretation of data, and drafting and revisions of the manuscript. PKJH was responsible for analysis and interpretation of the data and revisions of the manuscript. LYL was responsible for the study conception and design, acquisition of data, analysis and interpretation of data, and drafting and revisions of the manuscript. All authors have approved the final version of this manuscript for publishing and agree to be held accountable for all aspects of the work.

## Data Availability

Study materials can be made available upon reasonable request to the corresponding author.

## Acknowledgements

Not applicable.

## Notes

### Competing Interest Statement

The authors have declared no competing interest.

